# Polygenic liability to chronic multisite pain is associated with pain intensity and latent pain-distribution profiles in a depression-enriched cohort

**DOI:** 10.64898/2026.12.09.26370024

**Authors:** Bade Uckac, Sylvanus Toikumo, Zuriel Ceja, Luis M. García-Marín, Nicholas G. Martin, Dale R. Nyholt, Santiago Díaz-Torres, Henry R. Kranzler, Miguel E. Rentería

## Abstract

Chronic multisite pain (CMP) is heterogeneous in both intensity and anatomical distribution and frequently co-occurs with psychiatric disorders. It is unclear whether genome-wide polygenic liability to pain is associated with variation in pain intensity and distribution beyond its association with case status. We analysed 10,733 genotyped participants from the Australian Genetics of Depression Study, including 6,216 participants meeting the study definition of CMP and 4,517 controls. We derived polygenic scores (PGS) using SBayesRC from summary statistics from a large multisite chronic pain GWAS (N = 851,332). We tested associations of CMP PGS with case status and self-reported current and average pain intensity. Among cases, we used latent class analysis (LCA) to characterise pain-distribution profiles and examined associations between CMP PGS and latent class membership. We also performed sex-stratified analyses and PGS-by-sex interaction tests. Higher CMP PGS was associated with case status and with greater average and current pain intensity. This case-status association was consistent across alternative control definitions. LCA identified ten exploratory pain-distribution profiles. The Widespread high-burden profile was the smallest group (N = 101; 1.62%) and had the greatest anatomical pain burden and the highest mean CMP PGS. After FDR correction, higher CMP PGS was associated with membership in the Widespread high-burden, Widespread moderate-burden, Lower-limb dominant, and Upper-limb dominant classes.

These findings reflect an association between PGS and CMP subprofiles. Independent replication, externally validated predictive modelling and analyses that account for latent-class uncertainty are required before these findings may be clinically applicable.

**Perspective:** This study demonstrates that polygenic liability to chronic multisite pain is associated with pain intensity and anatomical pain-distribution profiles in a depression-enriched cohort. These findings highlight the potential value of integrating genetic information with detailed pain phenotyping to investigate heterogeneity in chronic pain.

## INTRODUCTION

Chronic pain is a complex, multidimensional experience that persists or recurs for longer than three months and can substantially limit daily functioning and quality of life ^27^. It affects approximately 20% of the Australian population, with prevalence increasing with age and generally higher in women ^1,3,4,8^. Chronic pain commonly affects multiple anatomical sites, including the lower back, neck, upper back, shoulders, upper arms, and extremities. Multisite chronic pain is often operationalised in population studies using counts or distributions of self-reported painful sites ^18,19^. This construct should be distinguished from the 1990 American College of Rheumatology classification of chronic widespread pain, which requires bilateral pain, pain above and below the waist, axial pain and a duration of at least three months ^30^. The present questionnaire did not directly establish all of these distribution criteria; accordingly, we refer to the study phenotype as chronic multisite pain (CMP).

CMP results from a complex interplay of biological, psychological, and social factors, and twin studies indicate moderate heritability (∼27–36%) ^6^. Psychiatric comorbidity is particularly common in CMP. In particular, depression is substantially overrepresented among individuals with CMP, with population-based studies demonstrating a high rate of co-occurrence between widespread pain and depressive symptoms, with evidence of shared genetic and environmental influences underlying this association ^16,31^. Genome-wide association studies (GWAS) have demonstrated shared genetic architecture between chronic pain and psychiatric phenotypes, suggesting that some genetic influences on chronic pain extend beyond isolated nociceptive mechanisms ^14,26^.

The clinical presentation of CMP also differs by sex, with women showing higher prevalence, greater symptom burden, and potentially stronger inherited susceptibility ^1,22^. A recent sex-stratified GWAS ^15^ reported a high but incomplete genetic correlation between male and female CMP, along with significantly higher SNP-based heritability in women than men (12.7% vs 9.7%) and substantially more female-specific loci, suggesting that chronic pain has a partially sex-dependent genetic architecture ^23^. Large GWAS meta-analyses have identified more than 300 loci associated with susceptibility to multidimensional chronic pain ^26^. However, broad multisite pain phenotypes do not fully capture the trait’s heterogeneity in anatomical distribution and symptom intensity. It therefore is unclear whether polygenic liability is distributed uniformly among affected individuals or varies across patterns of pain distribution and burden.

We used data from the Australian Genetics of Depression Study (AGDS) to investigate associations between polygenic liability to multisite chronic pain and heterogeneity in pain intensity and anatomical distribution. We aimed to: (i) quantify sex-stratified associations between the PGS and case-control status; (ii) test whether polygenic burden was associated with pain intensity; (iii) identify data-driven pain-distribution profiles using latent class analysis (LCA); and (iv) assess whether polygenic liability differed across these profiles.

## METHODS

### AGDS cohort profile

The AGDS is a large, community-based cohort enriched for mood disorders, with detailed mental-health, pain, lifestyle and genome-wide genetic data. The AGDS cohort comprises 20,689 adults recruited through assisted mailouts and a national media campaign ^5^. The cohort is predominantly female (75%), with a mean age of approximately 43 years. Following informed consent, participants completed an online questionnaire that included Module 7 (General health and lifestyle), which captured pain experiences and related health factors. We collected saliva samples for DNA extraction and genotyping using the Illumina Global Screening Array v2.0 ^5^. The QIMR Berghofer Human Research Ethics Committee reviewed and approved the study protocol (P2118) and all participants gave written, informed consent for the study.

### Phenotype definition and study design

At the time of this analysis (August 2026), questionnaire data were available for 22,374 participants in the AGDS. Participants with missing sex information (n = 120) or unresolved/invalid sex (n=29) were excluded, leaving 22,225 participants for genotype-based quality control. We also excluded 6,329 participants with missing genotype data, non-European ancestry, duplicate records, or other sample-level quality control exclusions, leaving 15,896 participants. CMP cases reported pain lasting at least three months and at least two positive responses among the 66 body-map points. Controls either reported main pain lasting less than three months (n=1,378) or had missing pain duration and an average chronic-pain rating of zero (n=3,444). We excluded 821 participants with pain lasting at least three months but fewer than two positive body-map points, 3,609 with both pain duration and average pain intensity missing, and 74 with missing pain duration and average pain intensity >0. This yielded a phenotype cohort of 11,392 participants (6,570 CMP cases and 4,822 controls). For analyses requiring CMP PGS and complete covariates, we additionally excluded 659 participants (354 cases and 305 controls), yielding 10,733 participants: 6,216 cases and 4,517 controls (**Figure 1**). We restricted the LCA and all other case-only analyses to the unchanged set of 6,216 PGS-complete CMP cases. We stratified analyses by sex where specified. Among cases, we assessed current and average pain intensity using 0–10 numeric rating scales.

**Figure 1.**
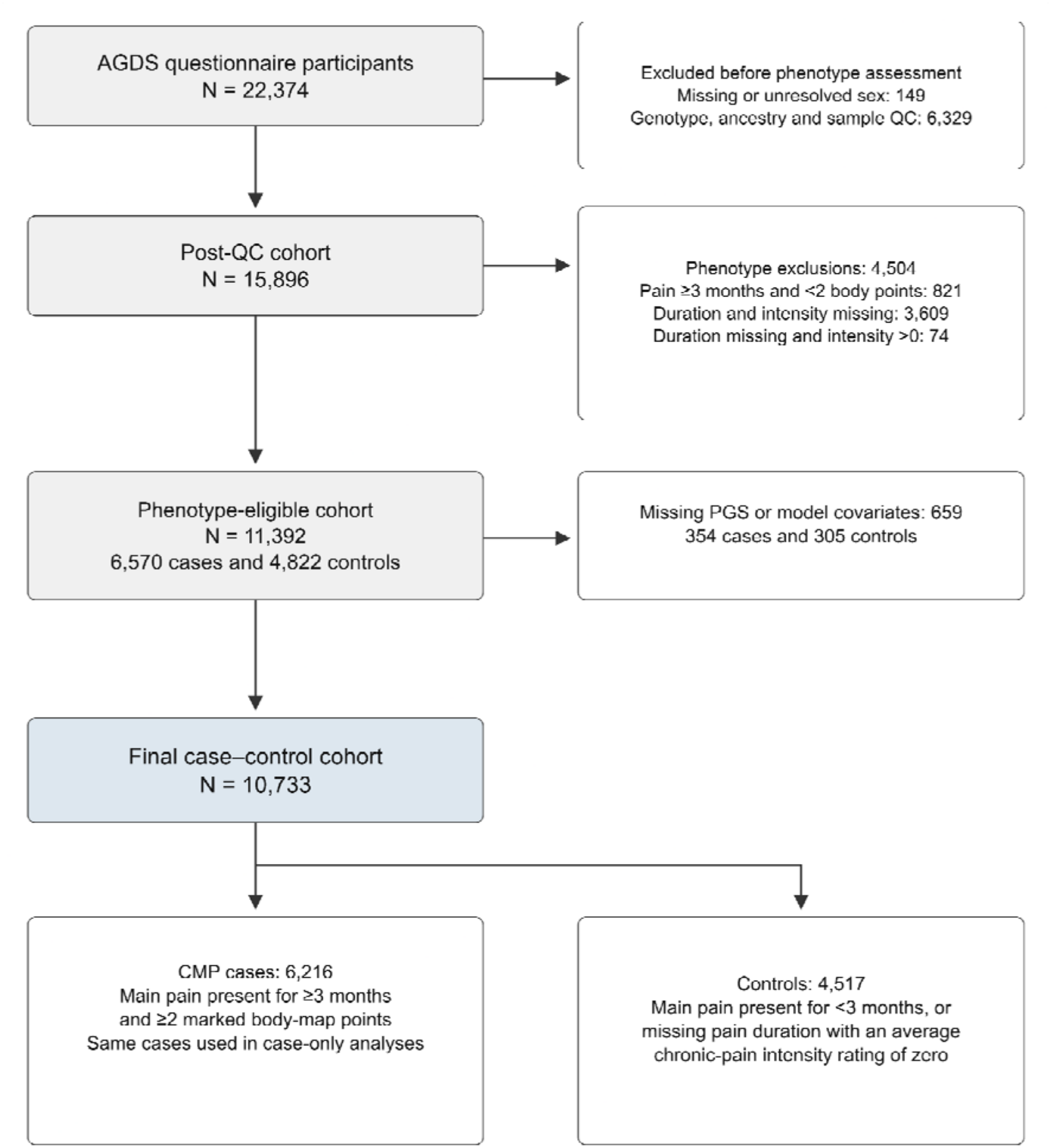
Study design and participant selection flow. The case-control analysis defined controls as participants reporting pain lasting less than three months or, when pain duration was missing, an average chronic-pain rating of zero. The final PGS-complete cohort included 10,733 participants (6,216 CMP cases and 4,517 controls).

### GWAS summary statistics for CMP

We obtained summary statistics from the secondary multisite chronic pain GWAS meta-analysis of 851,332 participants from the UK Biobank and Million Veteran Program. This discovery meta-GWAS excluded FinnGen from this analysis to assess potential confounding by differences in pain assessment and the founder effect in that cohort ^26^. The discovery phenotype indexed the number and distribution of self-reported painful body regions and was not a formal clinical diagnosis of chronic widespread pain. LDSC analysis indicated a strong genetic correlation with a previously published GWAS of chronic pain (*r*_g_ = 0.89, SE = 0.007, P < 1 × 10^-300^) ^14^.

The source meta-analysis reported cross-cohort genetic correlations of approximately 0.66–0.79, identified 343 conditionally independent loci (92 described as novel), and estimated SNP-based heritability (*h²* SNP) at approximately 0.05. Although genomic inflation was observed (λGC = 1.68), the LDSC intercept (1.20, SE = 0.02) indicated some residual inflation potentially attributable to confounding, including population stratification or cryptic relatedness. However, the attenuation ratio (0.09, SE = 0.01) suggested that approximately 9% of the excess inflation was attributable to factors captured by the LDSC intercept, indicating that the majority of the observed inflation was consistent with polygenicity rather than confounding. ^26^.

### Polygenic score analysis

We derived PGS using SBayesRC (v0.2.6) ^32^, which jointly models genome-wide GWAS summary statistics, linkage disequilibrium (LD), and functional genomic annotations.

We converted chronic-pain GWAS summary statistics to COJO format and removed palindromic A/T and C/G variants before processing. We harmonised summary statistics to the SBayesRC UK Biobank European-ancestry LD reference using “tidy”, retaining 6,209,554 variants; we imputed missing summary statistics using “impute”, yielding 7,356,518 variants. We estimated posterior effects using 591 LD blocks and baseline v2.2 functional annotations. The final SBayesRC output contained 7,356,518 variants, of which 7,325,544 (99.58%) had non-zero posterior mean effect estimates.

We used posterior SNP weights to calculate individual-level CMP PGS in the AGDS Release 11 HRC-imputed genotype data. We scored chromosome-wise using PLINK, loading 3,329,230 valid predictors across chromosomes 1–22. After scoring, we checked variant matching between the SBayesRC posterior-effect file and the target genotype data using target variants annotated with rsIDs. Of the 7,325,544 variants with non-zero posterior mean effects, 7,325,104 (99.994%) were represented by rsID and 7,323,637 (99.974%) had the SBayesRC effect allele represented in the target data; 1,467 matched variants had unresolved or monomorphic target alleles, and 440 were unmatched by rsID, with no informative allele mismatches identified. AGDS is independent of the chronic-pain discovery GWAS meta-analysis; therefore, there was no discovery–target sample overlap. We z-standardised PGS to a mean of 0 and an SD of 1 in the original PGS-complete reference cohort (N = 10,804), and retained this fixed scale for the case-control cohort, all sensitivity analyses and all case-only analyses.

We used multivariable logistic regression to estimate the association between each 1-SD increase in CMP PGS and CMP case status. The primary model included age, sex, self-reported lifetime depression diagnosis, PC1–PC10, and PGS. Sex-stratified models omitted sex, and a combined model included a PGS-by-sex interaction term. The primary analysis compared cases with controls reporting pain lasting less than three months or, when pain duration was missing, an average chronic-pain rating of zero. Sensitivity analyses used three alternative comparator definitions: previous complete-case cohort, participants with observed pain duration less than three months only, and participants with an average chronic-pain rating of zero. These analyses assessed association and were not interpreted as clinical prediction. Among CMP cases, we examined associations between standardised PGS and current and average pain intensity (0–10) using proportional-odds ordinal logistic regression, adjusted for age and PC1–PC10, with sex additionally included in combined models. PGS × sex interaction terms were tested for evidence of sex-based effect modification.

### Genotyping, quality control, imputation and PGS calculation

All AGDS participants were genotyped using the Illumina Global Screening Array v2.0. Variant-level quality control excluded markers with unknown or ambiguous genomic position or strand alignment, genotype missingness >5%, Hardy–Weinberg equilibrium *P* < 1 × 10^-6^, minor allele frequency (MAF) <1%, or GenTrain score <0.6. Sample-level genotype quality control excluded samples with unresolved sex discrepancies or sex-chromosome ploidy abnormalities, evidence of sample misidentification or duplication, non-physical patterns of relatedness, or low genotype call rate. We required a minimum post-marker-QC call rate of 97%, with thresholds of 97.5% or 98% applied in some genotyping batches. We did not use ancestry or phenotype as exclusion criteria during genotype sample quality control.

We imputed genotypes using the Michigan Imputation Server with the Haplotype Reference Consortium (HRC) r1.1 reference panel on the GRCh37 genome build. We used the existing quality-controlled AGDS Release 11 genotype dataset, removed participants who withdrew, and generated best-guess genotypes using a posterior genotype-probability threshold of 0.95. We selected European-ancestry participants at the analysis stage rather than during genotype sample QC, and we accounted for population structure in association analyses using the first ten genetic principal components (PC1–PC10).

### Latent class analysis of chronic multisite pain

We conducted LCA with 6,216 CMP cases to characterise heterogeneity in anatomical pain distribution using the poLCA package in R ^17^. We collapsed the 66 site-specific body-map indicators into 20 broader anatomical regions by combining bilateral and anatomically adjacent locations. Latent class analysis was applied to 20 binary region-level indicators (0 = no pain; 1 = pain): head, neck, shoulder, upper arm, elbow, forearm, wrist, hand, chest, abdomen, upper back, lower back, groin, buttock, hip, thigh, knee, lower leg, ankle and foot.

We estimated models with one to 15 latent classes using the expectation-maximisation algorithm. For each candidate class number, we ran 100 independent model fits from separate random initialisations (nrep = 1 per fit), with up to 10,000 iterations per fit ^17,25^. Model selection considered log-likelihood, Akaike information criterion (AIC) ^7^, Bayesian information criterion (BIC), entropy, minimum modal class size, reproducibility of the best log-likelihood across random starts, posterior classification certainty, and substantive interpretability of the anatomical profiles ^9,10^ (**Supplementary Table 1**). Examination of higher-order solutions indicated that the principal anatomical phenotypes were broadly preserved, with additional classes primarily reflecting subdivision or redistribution of existing profiles rather than wholesale reorganisation of the latent structure.

Considering these criteria jointly, we retained the 10-class solution as a parsimonious representation of pain-distribution heterogeneity. The smallest class contained 101 participants (1.62%), and 15 of 100 random starts reproduced the best log-likelihood. This frequency was greater than for the 11- and 12-class solutions, although multiple likelihood solutions remained across random starts.

We labelled classes descriptively based on their predominant anatomical distributions: Head-dominant, Lower-limb-dominant, Upper-limb-dominant, Lower-back-dominant, Widespread moderate-burden, Neck-shoulder-back-dominant, Buttock-dominant, Knee-buttock-distal-limb, Widespread high-burden, and Groin-pelvic/gluteal-dominant. The terms moderate-burden and high-burden refer to the relative anatomical extent of pain across the 20 region-level indicators and do not denote pain intensity, which was not included as an indicator in the LCA.

After estimating the model, we calculated posterior membership probabilities for each participant across the ten classes. We assigned participants to the class with the highest posterior probability for downstream analyses using modal classification ^11^. The mean maximum posterior probability was 0.780 (median = 0.832); 68.0% of participants had a maximum posterior probability ≥0.70, 54.8% ≥0.80, and 36.9% ≥0.90.

To assess robustness to classification uncertainty, we performed two sensitivity analyses. First, we recalculated anatomical profiles for participants with a maximum posterior membership probability ≥0.80. Second, we calculated posterior-probability-weighted anatomical profiles using all 6,216 CMP cases, allowing each participant to contribute to each class in proportion to their posterior membership probabilities. We compared these profiles with those obtained using modal class assignment across the 20 anatomical regions using Pearson correlations and mean absolute differences. Concordance was high for both the high-certainty (r = 0.985; mean absolute difference = 0.032) and posterior-probability-weighted (r = 0.998; mean absolute difference = 0.014) profiles, indicating that the principal anatomical patterns were robust to classification uncertainty.

### Statistical analyses and reporting

We used descriptive statistics to summarise participant characteristics, pain intensity, the number of affected anatomical regions, latent-class distributions, and osteoarthritis prevalence. We report continuous variables as means and standard deviations (SDs) and categorical variables as counts and percentages. **Figure 2** shows sex-stratified anatomical pain distributions across the original 66 body-map sites, and **Figure 3** shows them across the 20 collapsed anatomical regions.

**Figure 2.**
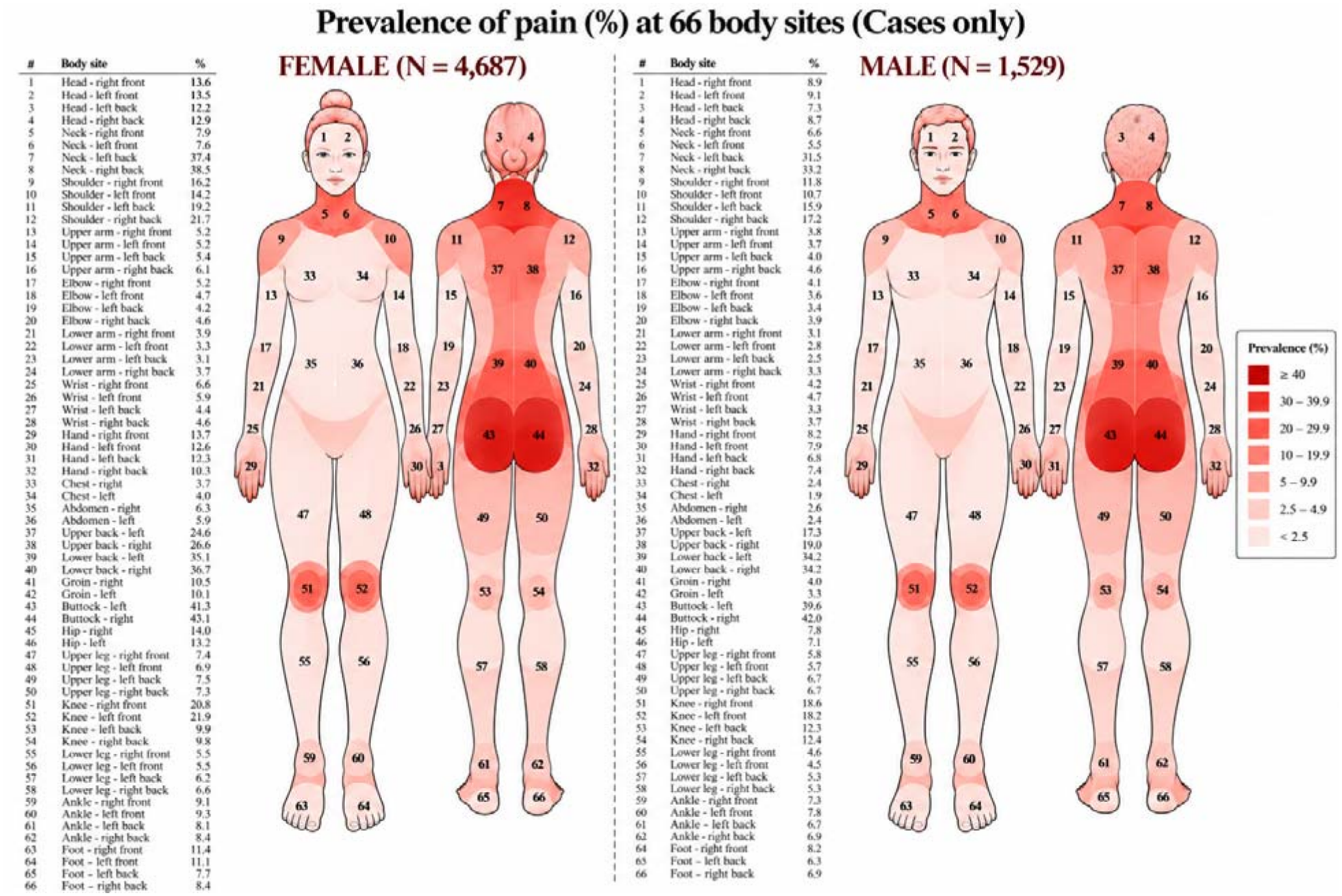
Sex-stratified anatomical pain distribution in CMP cases with detailed body-map data. Body maps show the sex-stratified prevalence of pain across the original 66 body-map sites among 4,687 female and 1,529 male CMP cases.

**Figure 3.**
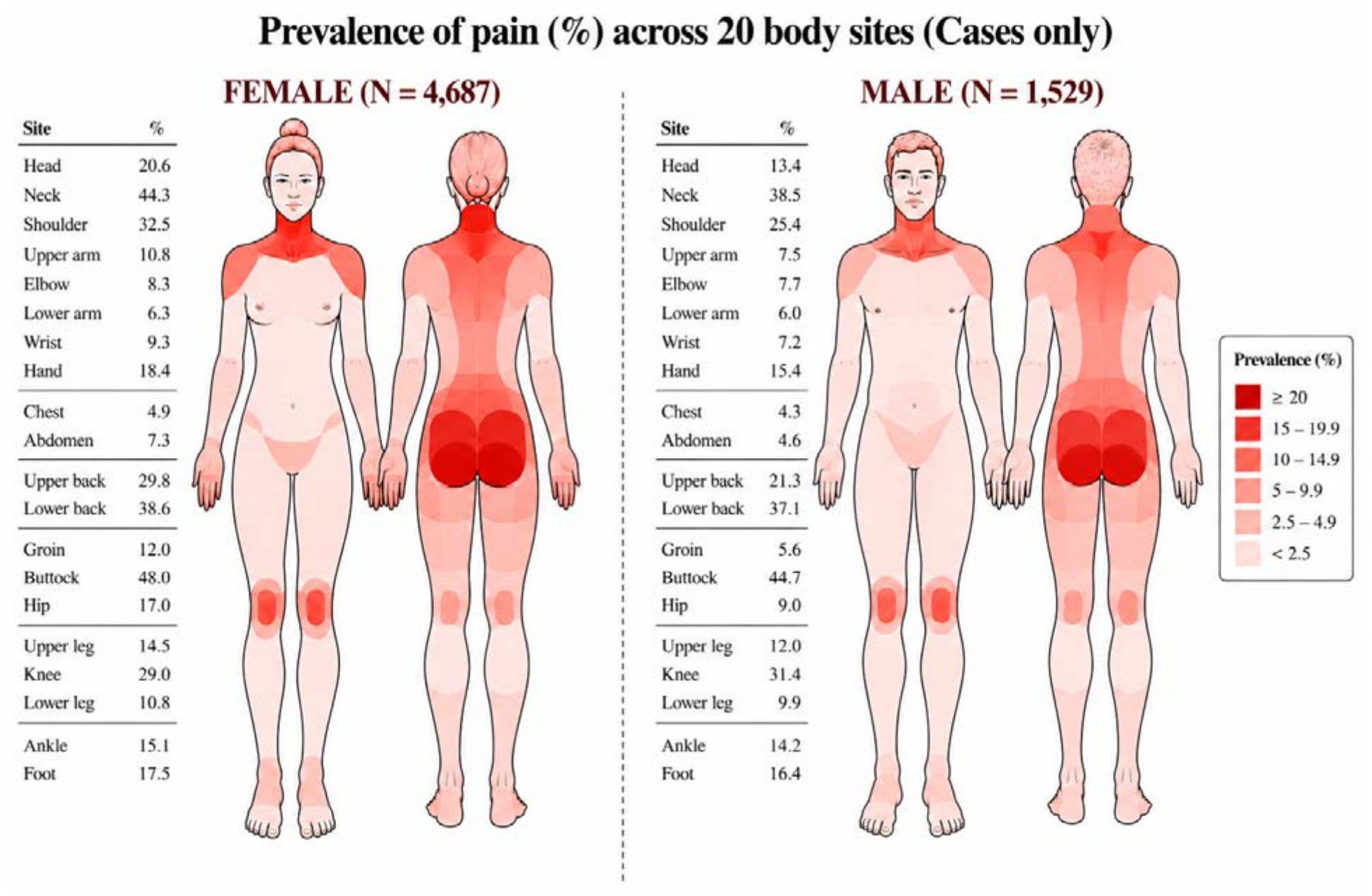
Sex-stratified anatomical distribution of chronic multisite pain. Body maps show the prevalence (%) of pain across 20 collapsed anatomical regions among 4,687 female and 1,529 male CMP cases.

We evaluated differences in standardised CMP polygenic score (PGS) between CMP cases and controls using multivariable regression, including sex-stratified analyses. Among CMP cases, we assessed differences in PGS across latent classes using multivariable linear regression, with standardised CMP PGS as the outcome and latent class membership as the predictor. We used the Head-dominant class (Class 1) as the common reference class for downstream class comparisons. We adjusted these class-based PGS models for age, sex, self-reported lifetime depression diagnosis and the first ten genetic principal components (PC1–PC10); sex-stratified models omitted sex as a covariate.

We performed post hoc anatomical enrichment analyses to descriptively characterise the anatomical specificity of the LCA-derived profiles. For each of the 20 binary anatomical-region indicators, we used Firth-penalised logistic regression ^12^ to compare each latent class with all remaining CMP cases. We estimated odds ratios and 95% confidence intervals and applied Benjamini–Hochberg FDR correction ^2^ across the 200 class-by-region comparisons. Because these analyses reused the anatomical indicators used to derive the latent classes, we interpreted them as descriptive characterisation rather than independent validation.

We assessed differences in osteoarthritis prevalence across latent classes using logistic regression adjusted for age and sex. We used the Head-dominant class (Class 1) as the reference, consistent with downstream class comparisons, and evaluated the overall contribution of latent class membership using a likelihood-ratio test. We applied Benjamini–Hochberg FDR correction across the nine class-specific contrasts.

To assess whether genetic liability differed by pain-distribution profile, we fitted a multinomial logistic regression ^29^ with latent class membership as the outcome and standardised CMP PGS as the predictor, using the Head-dominant class (Class 1) as the reference and adjusting for age, sex, self-reported lifetime depression diagnosis and PC1–PC10. Effect estimates are reported as ORs and 95% CIs per 1-SD increase in CMP PGS. Associations between CMP PGS and current and average pain intensity were additionally evaluated among CMP cases, including sex-stratified models and PGS-by-sex interaction terms. We used two-sided statistical tests, with nominal significance defined as *P* < 0.05. Where multiple comparisons were performed, Benjamini–Hochberg FDR-adjusted *P* values are reported as specified above. We conducted analyses in R version 4.5.0.

## RESULTS

### Participant characteristics

We included 10,733 participants in the PGS-complete case-control cohort: 6,216 (57.9%) CMP cases and 4,517 (42.1%) controls. Most participants were female (8,066; 75.2%), and 2,667 (24.8%) were male. The cohort mean age was 44.2 years (SD = 15.3). CMP cases were older than controls (46.3 ± 15.3 vs. 41.4 ± 14.8 years).

Among CMP cases, females reported higher current pain intensity than males (2.83 ± 2.35 vs. 2.53 ± 2.24). Current pain ratings were available for 4,666 of 4,687 females and 1,517 of 1,529 males, with 21 and 12 missing responses, respectively. Females also had higher average pain intensity than males (3.86 ± 2.22 vs. 3.61 ± 2.29), with complete average-pain data available for all 6,216 CMP cases. Females also had more affected anatomical regions than males (3.95 ± 2.93 vs. 3.31 ± 2.32), indicating a broader anatomical distribution of pain among females (**Figure 4A–C**). Consistent with the depression-enriched ascertainment of the AGDS, self-reported lifetime depression was highly prevalent in the analytic cohort (95.1%).

**Figure 4.**
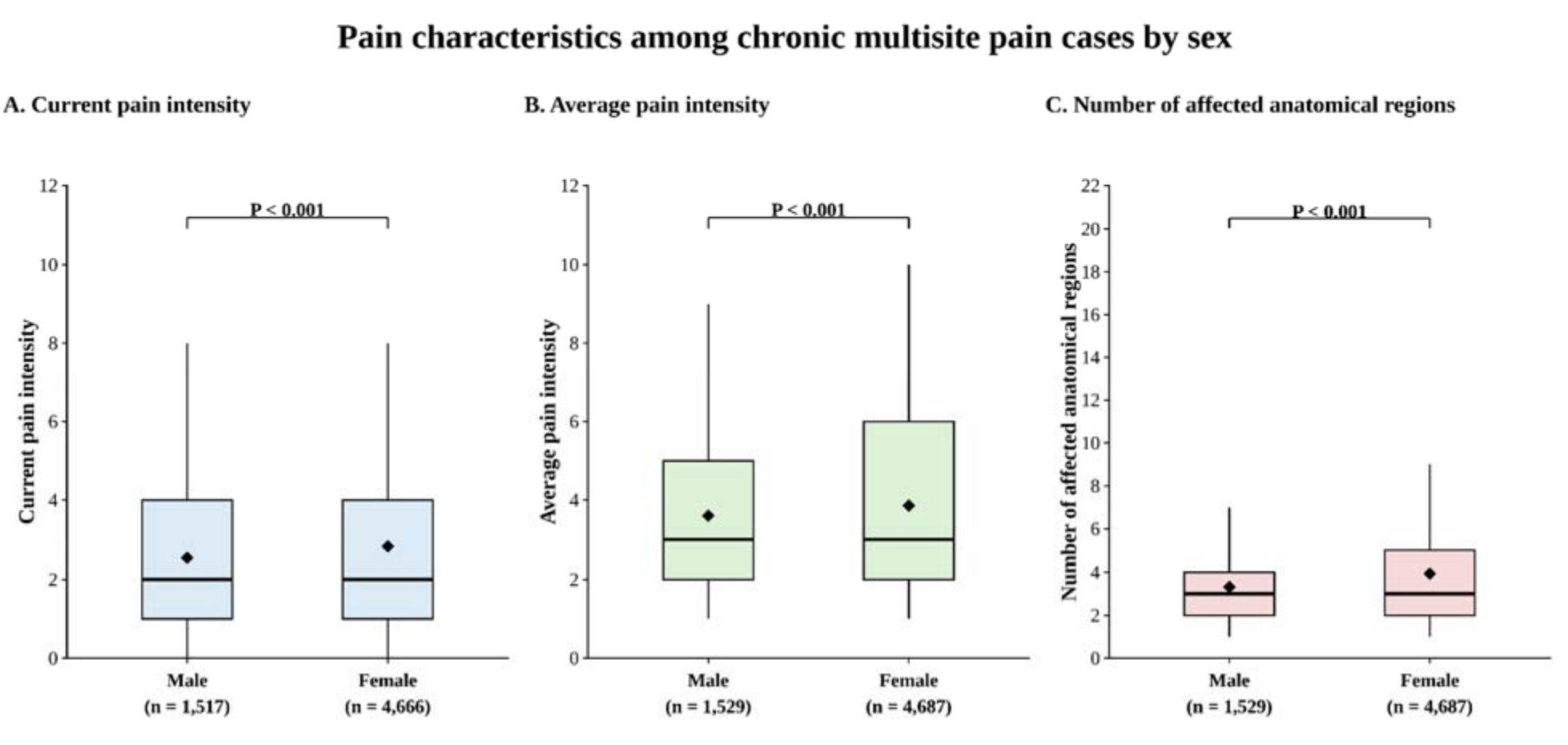
Pain characteristics among chronic multisite pain cases by sex. Sex-stratified distributions of (A) current pain intensity, (B) average pain intensity, and (C) number of affected anatomical regions among CMP cases. Boxes represent the interquartile range (IQR), horizontal lines indicate the median, whiskers extend to 1.5 × IQR, and black diamonds represent the mean for each group. Differences between females and males were assessed using Welch’s two-sample t-tests.

### Association between polygenic score and CMP case status

CMP PGS was higher in cases than controls in both sexes. Among females, mean standardised PGS was 0.101 ± 0.988 in 4,687 cases compared with −0.146 ± 1.018 in 3,379 controls. Among males, mean standardised PGS was 0.128 ± 0.951 in 1,529 cases compared with −0.167 ± 0.986 in 1,138 controls.

After adjustment for age, self-reported lifetime depression diagnosis and the first ten genetic principal components, higher CMP PGS was associated with case status in both sexes. We compared the discriminatory performance of the covariate-only model with that of the model additionally including CMP PGS. The AUC increased from 0.602 to 0.616 (ΔAUC = 0.014), indicating a modest improvement in discrimination following the inclusion of CMP PGS. Among females (n = 8,066), each 1-SD increase in CMP PGS was associated with 1.29-fold higher odds of CMP (OR = 1.29, 95% CI 1.23–1.35; P = 1.56 × 10^-27^). Among males (n = 2,667), the corresponding association was OR = 1.37 (95% CI 1.26–1.49; P = 7.47 × 10^-14^). The PGS-by-sex interaction was not statistically significant (interaction OR for males relative to females = 1.07, 95% CI 0.972–1.174; P = 0.173; **Supplementary Table 2**).

In the primary sample (N = 10,733), each 1-SD increase in CMP PGS was associated with 1.31-fold higher odds of CMP (OR = 1.31, 95% CI 1.26–1.36; P = 2.46 × 10^-39^) after adjustment for age, sex, self-reported lifetime depression diagnosis and PC1–PC10. The result was similar using the previous complete-case definition (OR = 1.30, 95% CI 1.248–1.351). The association remained significant but was smaller when controls were restricted to participants with observed pain duration below three months (OR = 1.15, 95% CI 1.08–1.22; **Supplementary Table 3**).

### Polygenic risk and pain intensity

**Figure 5** shows unadjusted mean average and current pain intensity across CMP PGS deciles, separately for females and males. For average pain intensity, each 1-standard-deviation increase in CMP PGS was associated with higher odds of reporting greater pain intensity in females (OR = 1.33, 95% CI = 1.26–1.40, *p* = 5.99 × 10^-28^) and males (OR = 1.20, 95% CI = 1.10–1.32, *p* = 8.50 × 10□□). Although the effect estimate was larger in females, the association did not differ significantly by sex (CMP PGS × sex interaction: OR = 1.08, 95% CI = 0.98–1.21, *p-*interaction = 0.135). Age was positively, but modestly, associated with average pain intensity in females (OR = 1.012, 95% CI = 1.008–1.015, *p* = 8.09 × 10⁻¹²) and males (OR = 1.021, 95% CI = 1.014–1.027, *p* = 5.12 × 10⁻¹¹) (**Supplementary Table 4A**).

**Figure 5.**
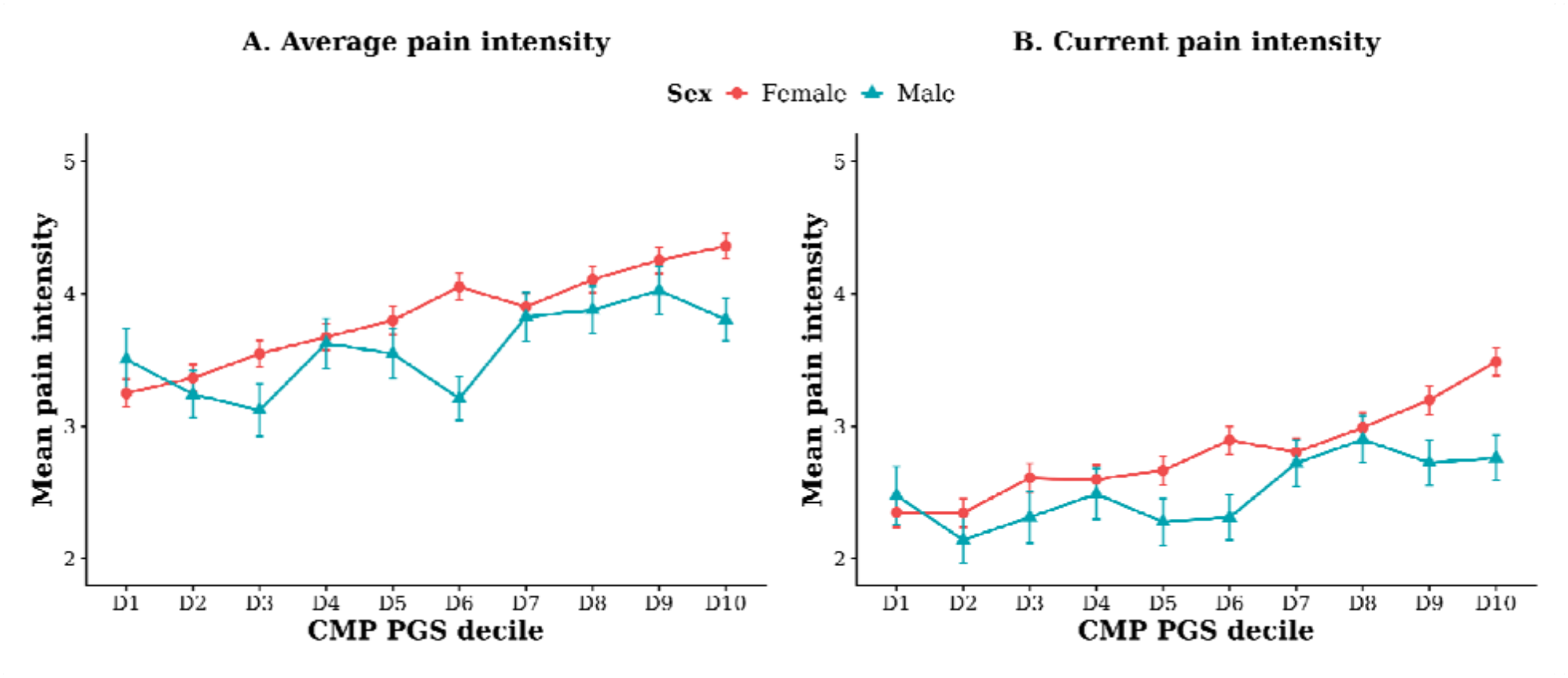
Average and current pain intensity across CMP polygenic score deciles, stratified by sex. We defined CMP PGS deciles using the fixed N = 10,804 score-standardisation reference cohort and z-standardised CMP PGS, providing common decile cut-points across sex and case status. The figure displays unadjusted mean pain intensity among CMP cases, stratified by sex (4,687 females and 1,529 males). Points and lines distinguish females and males by colour and symbol, and error bars represent ±1 standard error of the mean. Average pain intensity was available for all 6,216 CMP cases, whereas current pain intensity was available for 6,183 cases.

For current pain intensity, each 1-SDincrease in CMP PGS was also associated with higher odds of reporting greater pain intensity, both in females (OR = 1.30, 95% CI = 1.23–1.37, *p* = 1.79 × 10⁻²³) and males (OR = 1.19, 95% CI = 1.08–1.31, *p* = 2.93 × 10□□). The association did not differ by sex (CMP PGS × sex interaction: OR = 1.10, 95% CI = 0.99–1.22, *p-*interaction = 0.083). Age was positively associated with current pain intensity in females (OR = 1.003, 95% CI = 1.000–1.007, *p* = 0.045) and males (OR = 1.010, 95% CI = 1.004–1.016, *p* = 0.0021) (**Supplementary Table 4B**).

### Latent class model selection and classification sensitivity

Among the one- to 15-class models evaluated, AIC decreased progressively with increasing class number, reaching its minimum at 15 classes, whereas BIC reached its minimum at 12 classes and increased thereafter (**Supplementary Table 1**). Although BIC continued to improve through 12 classes, the additional model complexity was accompanied by smaller classes and reduced likelihood reproducibility. The smallest class contained 101 participants (1.62%) at 10 classes, compared with 64 (1.03%) at 11 classes and 50 (0.80%) at 12 classes, while the best log-likelihood was reproduced in 15/100, 8/100, and 7/100 random starts, respectively. Classification certainty also declined beyond 10 classes: 3,405 of 6,216 participants (54.8%) had a maximum posterior membership probability ≥0.80 in the 10-class solution, compared with 52.3% and 51.1% in the 11- and 12-class solutions, respectively.

Participant-level and anatomical-profile comparisons further supported retention of the 10-class solution. Several phenotypes were highly preserved in the higher-order solutions, with K10 classes 1 and 4 mapping completely to a single dominant class in both the 11- and 12-class solutions and classes 2, 3, 6, 7, and 10 also showing strong dominant mappings. The greatest redistribution occurred in K10 classes 5 and 8, suggesting that increasing the number of classes primarily introduced further subdivision or redistribution of existing phenotypes rather than a fundamental reorganisation of the latent class structure. Consistent with this interpretation, several K11 and K12 conditional anatomical profiles were nearly identical to their closest K10 counterparts, with profile correlations approaching 1.00, while other additional classes represented differentiated variants of broader K10 profiles. We therefore retained the 10-class solution based on statistical fit, class size, likelihood reproducibility, classification certainty, stability across higher-order solutions, and anatomical interpretability.

Sensitivity analyses demonstrated that the anatomical profiles of the retained solution were robust to classification uncertainty. Of the 6,216 CMP cases, 3,405 (54.8%) had a maximum posterior membership probability ≥0.80. Restricting the analysis to these high-certainty participants produced anatomical profiles that were highly concordant with those obtained using modal class assignment across the 200 class-by-region estimates (r = 0.985; mean absolute difference = 0.032). Concordance was even greater when we retained all participants and weighted anatomical profiles by posterior class-membership probabilities (r = 0.998; mean absolute difference = 0.014). At the individual-class level, correlations with the modal-assignment profiles ranged from 0.897 to 0.997 in the high-certainty analysis and from 0.990 to 0.999 in the posterior-weighted analysis. Together, these findings indicate that the principal anatomical profiles were broadly preserved after restricting or weighting class assignments (**Supplementary Table 1**).

### Anatomical pain signatures across latent pain classes

Latent class analysis identified ten exploratory profiles with distinct but partially overlapping anatomical pain distributions (**Figure 6A–J**). The two largest classes were Knee-buttock-distal limb (n = 1,539; 24.8%) and Neck-shoulder-back dominant (n = 1,508; 24.3%), followed by Buttock-dominant, Low-back dominant, and Widespread moderate-burden profiles. The remaining classes represented Groin-pelvic/gluteal-dominant, Head-dominant, Upper-limb-dominant, Lower-limb-dominant, and Widespread high-burden pain patterns. The widespread high-burden class showed the greatest overall anatomical burden, whereas the regional classes were distinguished by concentrated involvement of their corresponding anatomical regions (**Supplementary Figure 1**).

**Figure 6A–J.**
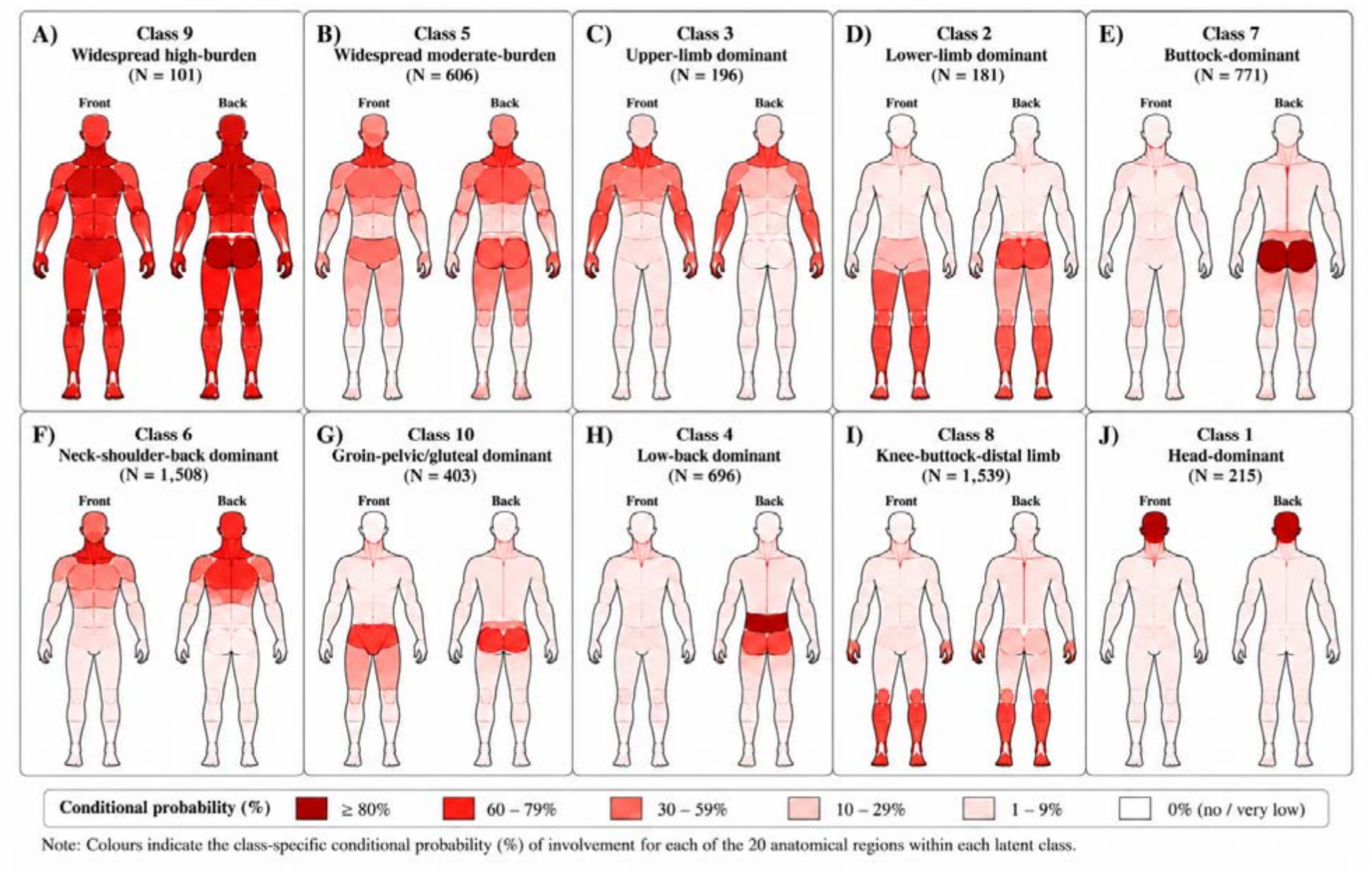
Anatomical pain distribution across the 10 latent pain classes. Front and back body maps illustrate the anatomical distribution of self-reported pain across the 20 collapsed body regions for each latent class. Colours represent the model-estimated conditional probability of pain endorsement within each class for each anatomical region, with increasing colour intensity indicating a higher model-estimated conditional probability. Classes follow the common presentation order used in the supplementary figures; original class IDs are retained.

Classification certainty was moderate, with overlap between profiles. The mean maximum posterior probability was 0.780, with 54.8% of participants having a maximum posterior probability ≥0.80. Sensitivity analyses showed strong concordance between the modal-assignment profiles and both high-certainty (r = 0.985) and posterior-probability-weighted (r = 0.998) profiles, supporting the robustness of the principal anatomical patterns despite residual classification uncertainty.

Osteoarthritis was reported by 1,662 of 6,216 CMP cases (26.7%) and varied substantially across latent classes (**Supplementary Table 5A**). After adjusting for age and sex, class membership was strongly associated with osteoarthritis (likelihood-ratio χ² = 216.52, df = 9, *P* = 1.13 × 10□□¹). Relative to Head-dominant, osteoarthritis odds were higher in the Widespread moderate-burden (OR = 5.44, 95% CI 3.22–9.67), Widespread high-burden (OR = 5.11, 95% CI 2.58–10.38), and Knee-buttock-distal limb (OR = 4.96, 95% CI 3.00–8.66) classes. We also observed higher odds for the Upper-limb-dominant, Lower-limb-dominant, Buttock-dominant, and Neck-shoulder-back-dominant classes. Overall, seven of nine contrasts remained significant after FDR correction, whereas the Low-back dominant and Groin-pelvic/gluteal dominant classes did not differ significantly from the reference (**Supplementary Table 5B**).

### Pain site counts and intensity

Pain burden varied across the ten latent classes. The Widespread high-burden class showed the greatest anatomical burden, with a mean of 15.74 affected regions (SD = 2.42), and also had the highest current (6.04, SD = 2.15) and average (6.49, SD = 1.87) pain intensity (**Supplementary Figure 2B1–B2**). The Widespread moderate-burden class showed the next-greatest anatomical burden (8.27 regions, SD = 1.89), followed by the Upper-limb dominant (7.01 regions, SD = 2.23) and Lower-limb dominant (5.41 regions, SD = 1.73) classes (**Supplementary Figure 2A**).

At the opposite end of the distribution, the Head-dominant class had the lowest anatomical burden (1.38 regions, SD = 0.51) and lowest current pain (2.09, SD = 2.12), whereas the Low-back dominant class had the lowest average pain intensity (3.22, SD = 2.09).

### Age and sex distribution

Demographic characteristics varied across the ten latent classes. The Knee-buttock-distal limb class was the oldest (mean age 52.01 years, SD = 14.44), followed by the Buttock-dominant class (mean age 51.16 years, SD = 14.16), whereas the Groin-pelvic/gluteal dominant class was the youngest (mean age 38.29 years, SD = 14.48) (**Supplementary Table 5A**). Females comprised the majority of every class, consistent with the CMP sample’s overall female predominance (75.4% female). The Widespread high-burden class had the highest female representation (88.1%), followed by the Groin-pelvic/gluteal dominant class (87.1%) and the Widespread moderate-burden class (84.7%). The Low-back dominant class showed the lowest female proportion (67.2%) (**Supplementary Figure 3**).

Firth-penalised logistic regression further supported anatomical differentiation between the latent profiles. In class-versus-remainder analyses across the 20 anatomical regions, 183 of 200 comparisons (10 classes × 20 regions) remained significant after FDR correction (**Supplementary Figure 4**). The strongest anatomical enrichments closely matched each profile’s defining features. Because these comparisons reused the anatomical indicators used to derive the classes, we interpreted them as descriptive characterisation rather than independent validation.

### Polygenic score variation across latent pain classes

Mean standardised CMP PGS varied across the ten latent classes, ranging from 0.003 (SD = 0.931) in the Head-dominant class to 0.463 (SD = 1.036) in the Widespread high-burden class. Latent class membership was associated with CMP PGS in the overall adjusted model (*F* = 6.21, *P* = 9.02 × 10^-9^). Relative to Head-dominant, CMP PGS was higher in the Widespread high-burden (β = 0.475, 95% CI 0.244–0.705; FDR *P* = 5.10 × 10□□), Widespread moderate-burden (β = 0.286, 95% CI 0.133–0.438; FDR *P* = 0.0011), Lower-limb dominant (β = 0.227, 95% CI 0.034–0.420; FDR *P* = 0.048) and Upper-limb dominant (β = 0.225, 95% CI 0.036–0.414; FDR *P* = 0.048) classes (**Supplementary Table 6A**).

In sex-stratified analyses, the overall class effect was significant in females (*P* = 6.67 × 10^-7^) but not in males (*P* = 0.056). In females, the Widespread high-burden and Widespread moderate-burden classes had higher CMP PGS than Head-dominant after FDR correction. The same two contrasts survived FDR correction in males, although the global class effect did not reach nominal significance in the male-stratified model (**Supplementary Table 6B**).

### Associations between CMP PGS and latent class membership

In multinomial logistic regression using the Head-dominant class (Class 1) as the common reference, higher CMP polygenic liability was associated with membership in four latent pain classes. The strongest association was observed for the Widespread high-burden class (OR per 1-SD increase in CMP PGS = 1.66, 95% CI 1.30–2.13; FDR *P* = 4.34 × 10□□), followed by the Widespread moderate-burden class (OR = 1.35, 95% CI 1.15–1.58; FDR *P* = 0.0012). Higher CMP PGS was also associated with membership in the Lower-limb dominant (OR = 1.27, 95% CI 1.04–1.56; FDR *P* = 0.049) and Upper-limb dominant (OR = 1.27, 95% CI 1.04–1.55; FDR *P* = 0.049) classes. No other class contrast remained significant after FDR correction (**Supplementary Table 7**).

### Sex differences in pain intensity across latent classes

There was no evidence of significant within-class sex differences in either current or average pain intensity across the ten latent pain classes. None of the female–male comparisons remained significant after FDR correction for current pain (all FDR *P* ≥ 0.554; **Supplementary Table 8A**) or average pain (all FDR *P* ≥ 0.423; **Supplementary Table 8B**).

## DISCUSSION

Chronic multisite pain is subjective and difficult to fully characterise with a single self-reported body map. CMP cases represented 6,216 of the 10,733 participants in the PGS-complete case-control sample. PGS was associated with case status and pain intensity, and LCA identified ten overlapping pain-distribution profiles. Polygenic liability also varied across these profiles, with the Widespread high-burden class showing the highest mean standardised CMP PGS. These findings describe associations and heterogeneity; they do not establish causal mechanisms, clinically validated subtypes or clinical predictive utility.

Polygenic scores for multisite chronic pain were associated with CMP case status in both sexes. The association was stable when controls were defined using observed pain duration or an explicit average-pain rating of zero, and it remained significant when controls were restricted to participants reporting pain for less than three months. The smaller, but non-zero estimate with this stricter comparator is expected because that group reported recent pain rather than no pain. PGS-by-sex interaction tests provided no evidence of effect modification for case status or for average or current pain intensity. The predominantly male discovery sample and predominantly female target sample may limit the precision and transportability of sex-stratified estimates.

The latent classes differed in regional weighting, but most were enriched across multiple anatomical sites and varied in overall extent and burden. The findings therefore support overlapping exploratory pain-distribution profiles rather than anatomically discrete syndromes. Although this pattern is compatible with hypotheses involving altered central nociceptive processing, the present cross-sectional analysis did not measure nociplastic mechanisms and therefore cannot establish their presence ^20,21^. The Widespread high-burden profile had the greatest multisite involvement and pain intensity, but its small size (n = 101; 1.6% of CMP cases) warrants cautious interpretation. Nevertheless, classification sensitivity analyses showed strong concordance between modal-assignment profiles and both high-certainty (r = 0.985) and posterior-probability-weighted profiles (r = 0.998), suggesting that the principal anatomical patterns were robust to classification uncertainty.

Osteoarthritis prevalence varied substantially across the ten latent classes, with the highest in Knee-buttock-distal limb (43.6%) and Widespread moderate-burden (39.6%). Class membership remained strongly associated with osteoarthritis after adjustment for age and sex. Compared with the Head-dominant class, seven of nine class contrasts remained significant after FDR correction, with the largest odds for Widespread moderate-burden, Widespread high-burden, and Knee-buttock-distal limb profiles. The Low-back-dominant and Groin-pelvic/gluteal-dominant classes did not differ significantly from the reference. These findings suggest differential osteoarthritis burden across the pain profiles but do not support interpreting any latent class as an osteoarthritis-specific subtype ^28,13,24^.

This study has several limitations. The operational CMP definition relied on self-reported pain duration and marked body-site regions and did not use the formal 1990 ACR distribution criteria for chronic widespread pain. The data did not include a separate upstream questionnaire-screening variable, so we classified participants with missing pain duration as controls only when they explicitly recorded an average chronic-pain rating of zero; we excluded participants with ambiguous missingness. Sensitivity analyses using alternative control definitions produced consistent associations, but some phenotype misclassification is possible. The cohort was enriched for depression and predominantly female, limiting generalisability and the precision of sex comparisons. The LCA model selection involved a trade-off between fit and interpretability: 54.8% of participants had a maximum posterior probability of at least 0.80, and downstream analyses used modal assignment without propagating classification uncertainty. High-certainty and posterior-probability-weighted sensitivity analyses showed strong concordance for the anatomical profiles, but did not assess the robustness of downstream PGS or osteoarthritis associations to classification uncertainty. The Firth-penalised anatomical analyses reused the indicators that defined the classes, thereby providing descriptive characterisation rather than independent validation. Finally, we assessed pain cross-sectionally, which precludes inference about trajectories or causality.

In this depression-enriched cohort, polygenic liability to multisite chronic pain was associated with CMP case status, pain intensity and exploratory latent pain-distribution profiles. The results support heterogeneity in the anatomical distribution and burden of chronic pain, but they do not establish clinically validated subtypes, causal mechanisms or predictive utility.

Future work should apply harmonised phenotype definitions, replicate the latent profiles in independent cohorts, propagate classification uncertainty and evaluate any predictive model using internal resampling and external validation. Longitudinal phenotyping will be needed to determine how pain distribution profiles change over time and whether genetic associations remain stable across disease trajectories.

## Data Availability

All data produced in the present study are available upon reasonable request to the authors.

## AUTHOR CONTRIBUTIONS

BU: Formal analysis, Methodology, Writing – original draft. MER: Conceptualisation, Methodology, Resources, Supervision, Writing – original draft. SDT and DRN: Supervision, Writing – review & editing. ZC and LGM: Formal analysis, Writing – review & editing. NGM: Conceptualisation, Methodology, Investigation, Writing – review & editing. HRK and ST: Investigation, Resources, Writing – review & editing. All authors contributed to interpreting the findings, approved the final manuscript for publication, and agree to be accountable for the work, including ensuring that concerns about its accuracy or integrity are appropriately investigated and resolved.

## ACKNOWLEDGMENTS

BU is supported by the QUT TFS International Tuition Fee Scholarship and a QIMR Computational Neurogenomics Scholarship. MER acknowledges fellowship support from the Rebecca L. Cooper Medical Research Foundation (F20231230), awarded through the Al & Val Rosenstruss Fellowship. The AGDS was primarily funded by Australia’s National Health and Medical Research Council (NHMRC) grant (APP1086683). HRK is supported by grants from the U.S. National Institute on Alcohol Abuse and Alcoholism (R01 AA030056), the U.S. Department of Veterans Affairs (I01 BX004820), and the Mental Illness Research, Education, and Clinical Center at the Crescenz VAMC. ST is supported by grants from the U.S. National Institute of Drug Abuse (K99 DA060906).

## DATA SHARING STATEMENT

The study authors, Henry R. Kranzler and Sylvanus Toikumo, provided GWAS summary statistics directly. Subject to source-data agreements and participant consent, we will deposit the score definition, variant weights, and harmonisation metadata required to calculate the PGS in the PGS Catalogue (https://www.pgscatalog.org/) following publication. Individual-level AGDS genotypes, phenotypes and participant PGS will not be made publicly available.

