## Supplementary Figures for "Polygenic liability to chronic multisite pain is associated with pain intensity and latent pain-distribution profiles in a depression-enriched cohort"

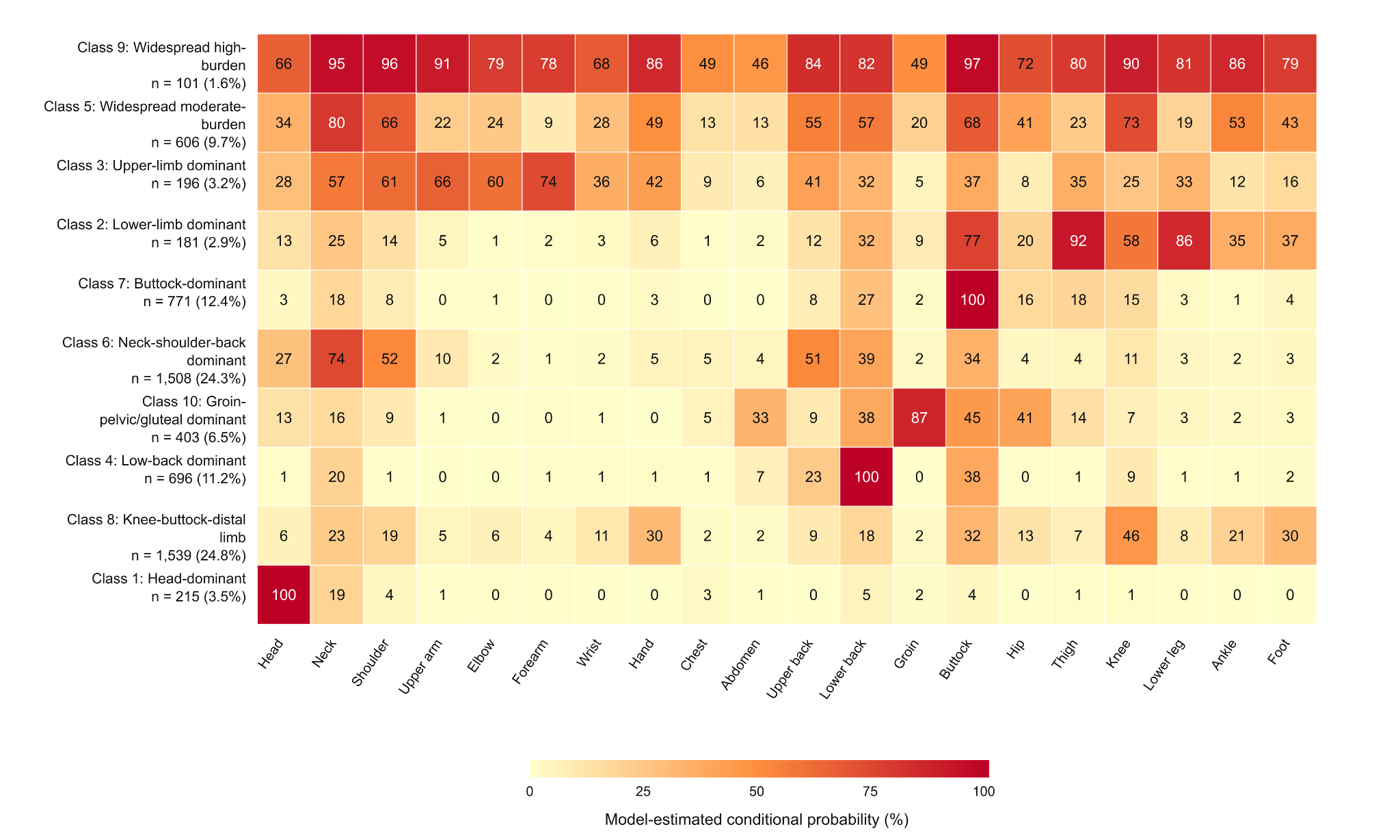

**Supplementary Figure 1. Model-estimated anatomical response probabilities across the ten latent classes.** Heatmap showing the latent class analysis (LCA)-estimated conditional probability of pain endorsement for each of the 20 collapsed anatomical regions conditional on latent-class membership. Classes follow the common presentation order used in the main and supplementary figures, with original class IDs retained. Darker red shading indicates a higher model-estimated conditional probability of pain endorsement within the corresponding anatomical region. Class sizes and percentages of the total LCA sample (N = 6,216 CMP cases) are shown for each profile. These values represent model-estimated conditional item-response probabilities and should not be interpreted as observed proportions among participants assigned to each class.

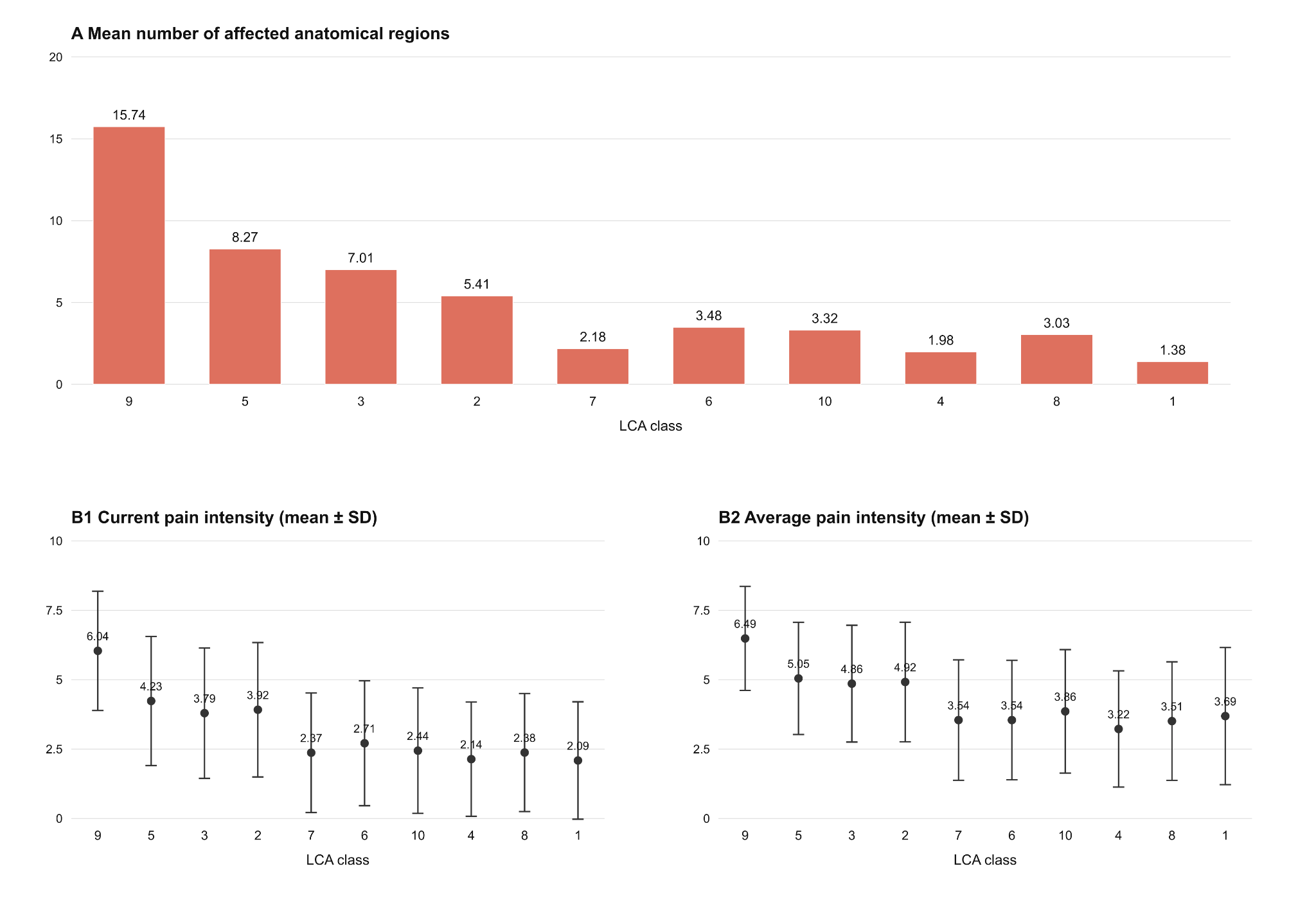

**Supplementary Figure 2. Pain burden and pain intensity across latent pain classes.** (A) Mean number of affected anatomical regions among participants assigned to each of the ten latent pain classes, shown in the common class presentation order, with original class IDs retained. (B) Pain intensity across latent classes, showing (B1) current pain intensity and (B2) average pain intensity as mean ± SD. Current pain was available for 6,183 of 6,216 CMP cases, whereas average pain was available for all 6,216 cases. Unlike the model-estimated conditional response probabilities shown in Supplementary Figure 1, these panels summarise observed participant-level outcomes among individuals assigned to each latent class by modal posterior probability.

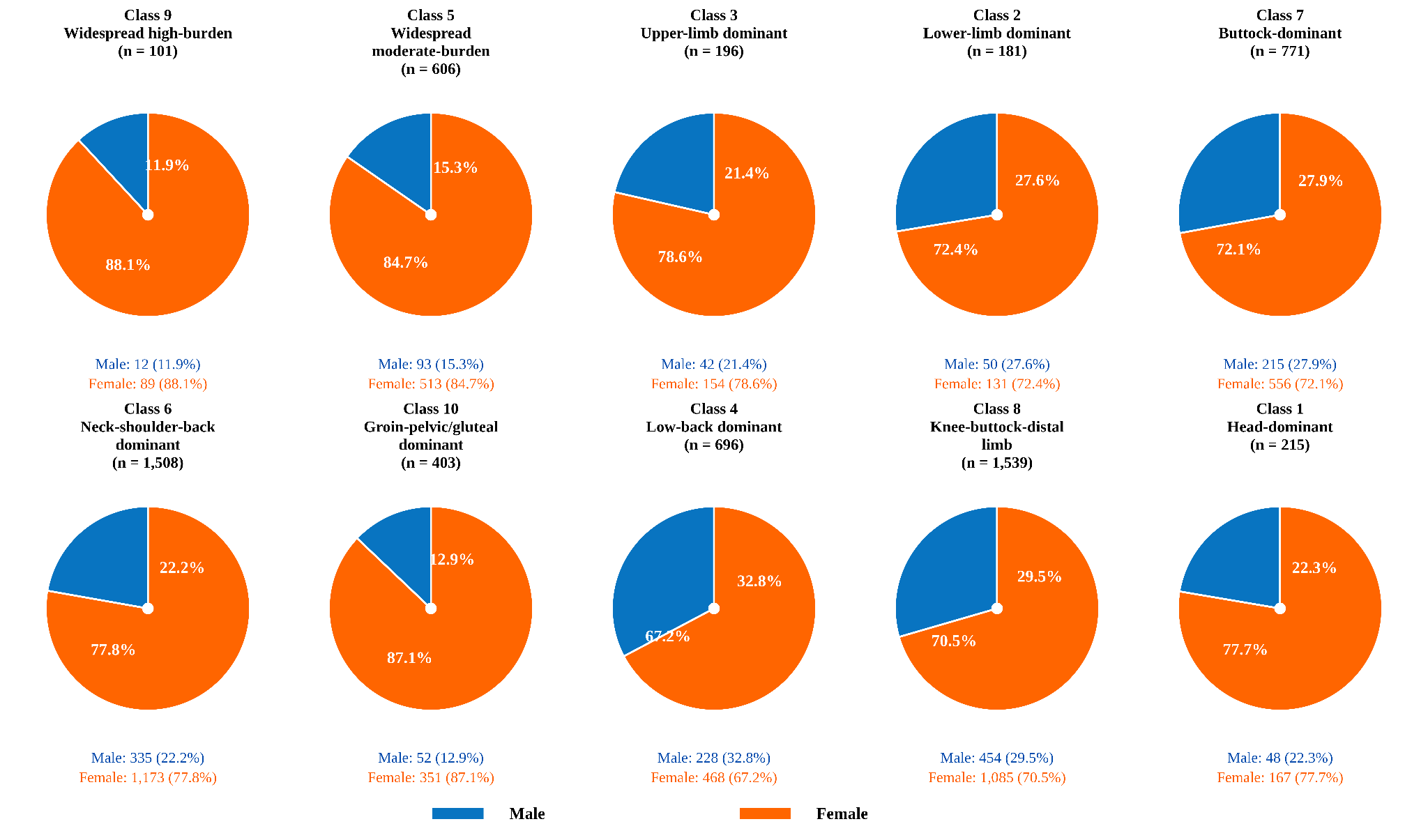

**Supplementary Figure 3. Sex distribution across the ten latent pain classes.** Pie charts show the proportions of male and female participants within each latent class among the 6,216 CMP cases included in the final ten-class LCA solution. Corresponding sex-specific counts and percentages are displayed for each class. Class membership is based on modal posterior-probability assignment.

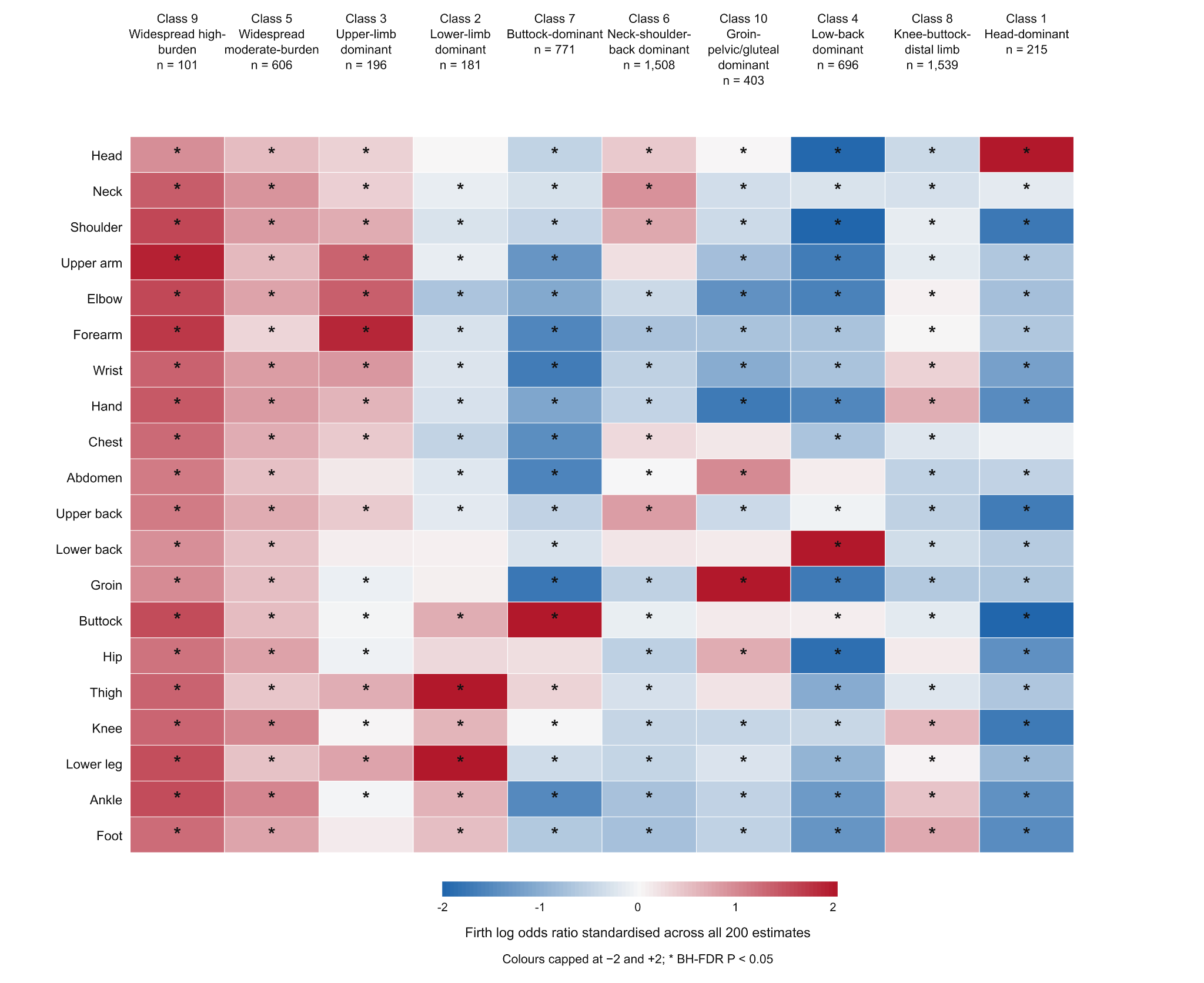

**Supplementary Figure 4. Firth-penalised anatomical specificity across latent pain classes.** Heatmap showing the relative anatomical specificity of the ten latent pain classes across 20 anatomical regions among 6,216 CMP cases. For each latent class and anatomical region, Firth-penalised logistic regression compared membership in that class with membership in all other classes combined. Colours represent Firth log-odds ratios, centred and scaled across all 200 class-by-region estimates. Red and blue indicate values above and below the overall mean log odds ratio, respectively; the colour-scale midpoint does not represent an odds ratio of 1. Colours are capped at z = −2 and +2. Asterisks denote associations that remained significant after Benjamini–Hochberg false-discovery-rate correction across the 200 class-by-region comparisons. These analyses are descriptive rather than independent validation because the same anatomical indicators used for class characterisation contributed to the derivation of the latent classes.
